# Development of a daily dietary scoring system and its relationship with the characteristics of older adults: A prospective study

**DOI:** 10.64898/2026.12.03.26368813

**Authors:** Hiroshi Yamamoto, Thomas Svensson, Ung-il Chung, Akiko Kishi Svensson

**Author notes:** **Corresponding Author** Akiko Kishi Svensson, Precision Health, Department of Bioengineering, Graduate School of Engineering, The University of Tokyo, 7-3-1 Hongo, Bunkyo-ku, Tokyo 113-8656, Japan.

## Abstract

**Background:** Traditional dietary assessment methods poorly capture daily fluctuations and are inadequate for continuous monitoring.

**Objective:** To quantify daily intake across five major food groups (staple, main and side dishes, dairy, and fruits), we developed a scoring system, the ‘SV balance score’, based on the Japanese Food Guide Spinning Top. We hypothesised that the daily score could (1) identify food-groups imbalance; (2) relate to lifestyle patterns; and (3) yield longitudinal summary statistics associated with participant characteristics.

**Materials & Methods:** In this 3-month prospective observational study, 30 community-dwelling older adults (mean age, 83 years) recorded daily food-group SVs and meal consumption on a tablet device, whilst wearable devices monitored physical activity and sleep. Baseline dietary habit questionnaires were obtained.

**Results:** Daily tablet device compliance was high (mean ± SD: 94.5 ± 5.09%). Scores varied across participants: some maintained high, stable scores, whereas others exhibited greater fluctuations or lower scores. In linear mixed models, per 1-SD increase in food-group servings, the SV balance score increased for staple dishes (β=4.60, 95% CI 4.15– 5.04), side dishes (β=5.92, 95% CI 5.46–6.37), and fruits (β=2.49, 95% CI 2.08–2.91). In multilevel logistic models, each 1-point higher score was associated with higher odds of breakfast (OR 1.105, 95% CI 1.075–1.137), lunch (OR 1.067, 95% CI 1.042–1.092), and dinner (OR 1.086, 95% CI 1.055–1.118). In 3-month summary analyses, skipping breakfast ≥3 times/week was associated with lower mean score (β=−9.78, 95% CI −18.94 to −0.62) and greater score variability (CV; β=0.048, 95% CI 0.008–0.087).

**Conclusions:** Despite the limited sample size, the SV balance score captured informative daily dietary patterns, providing a scalable framework for continuous dietary monitoring in older adults.

**Trial registration:** UMIN-CTR, ID: UMIN000045789, https://center6.umin.ac.jp/cgi-open-bin/ctr/ctr_view.cgi?recptno=R000052275.

## Background

Appropriate dietary assessment methods are essential to maintain healthy dietary habits. Various methods and practical guidelines have been introduced to quantitatively evaluate nutrient intake and daily meal composition [1, 2].

The self-administered Food Frequency Questionnaire (FFQ), Diet History Questionnaire (DHQ), and Brief-type DHQ (BDHQ) are widely used to assess long-term dietary intake [3]. Several dietary scoring systems based on these questionnaires have been developed [4–7]. Current in-depth methods for evaluating dietary intake include the 24-hour dietary recall (24-h recall) and, more recently, techniques utilising image recognition and mobile applications [8, 9]. Despite their usefulness in quantifying nutrient and food group-based intake, these methods have limitations regarding the time and effort required for data collection and analysis, with the validity of some methods remaining under development [10, 11]. Since these approaches capture intake as single snapshots, or as short-/long-term habitual averages, their utility in daily and continuous monitoring remains limited, thus missing the daily dynamics; actual dietary habits fluctuate daily. Therefore, visualisation of daily dietary status can provide realistic, timely, and actionable insights, promoting self-awareness and triggering behavioural change [12, 13].

Many countries have issued practical dietary guidelines to promote healthy eating habits [14–23]. In Japan, the Ministry of Health, Labour and Welfare (MHLW) and the Ministry of Agriculture, Forestry and Fisheries introduced the ‘Japanese Food Guide Spinning Top’ (JFGST) in 2005, which encourages the balanced intake of five major food groups: staple, side, and main dishes, dairy, and fruits. A scoring method based on the JFGST, using FFQ data (Food Guide Score) [7] and DHQ and BDHQ data (food-based diet quality score), has already been proposed [24]. Furthermore, older adults are particularly vulnerable to nutrition-related risks such as frailty, undernutrition, and sarcopenia [25, 26], representing a critical population for dietary visualisation and continuous monitoring.

Accordingly, the authors propose focusing on the composition of daily meals as a foundation for simplified and sustainable assessment tools. This approach enables continuous use in real-life settings and supports practical dietary monitoring by assessing the food groups, rather than the precise nutrient quantities, that are consumed daily. However, to the best of the authors’ knowledge, no practical method currently exists for routine qualitative dietary assessment.

Therefore, to address this gap, this study aimed, primarily, to develop a practical serving (SV)-based scoring method (SV balance score), grounded in the JFGST, and secondarily, to evaluate the applicability of the SV balance score for the simple, continuous monitoring of daily dietary balance in real-life settings, wherein the objectives were three-fold, namely, (1) contribution of food groups: among the five groups emphasised in the JFGST, identify those that positively contribute to high daily scores and determine the groups that are insufficient or excessive; (2) association with lifestyle habits: higher daily scores were hypothesised to align with more desirable lifestyle patterns, specifically, regular eating habits, greater physical activity, and longer sleep duration; and (3) summary statistics derived from longitudinal data: the sequence of the daily scores that may permit derivation of participant-level indicators that summarise each participant’s overall level and variability over the observation period and capture information not represented by snapshot- or average-based dietary data and enable association with participant characteristics.

## Materials & Methods

### Study design and participants

This 3-month prospective observational study enrolled 30 retired community-dwelling older adults aged ≥80 years living in the Kanto region, Japan. The inclusion criteria were as follows: the ability to (1) continuously wear wearable devices, including during sleep; (2) charge the device independently or with caregiver assistance; and (3) operate a tablet device (hereinafter, Tablet) for daily data input. The exclusion criteria were as follows: (1) certification for long-term care, (2) apparent cognitive impairment, (3) medical history or conditions known to affect cognitive function, (4) clinically significant diseases, (5) participation in any intervention trials within the past month, or (6) any other condition deemed inappropriate by the investigators.

Baseline assessments were conducted at the initial visit. In addition, participants completed questionnaires on lifestyle and dietary habits and medical history. Dietary habits were assessed via 13 questions adapted from the standard questionnaire and related dietary-habit items used in health guidance in Japan’s Specific Health Checkups and Health Guidance, as defined by the MHLW [27]. Participants recorded their daily intake via the Tablet provided at study commencement. Detailed instructions were provided on device operation for daily data recording. At study conclusion, a brief follow-up assessment comprising physical measurements and a short questionnaire was conducted to capture changes over time.

### Daily monitoring

#### Tablet-based daily intake self-reporting

Participants self-reported the number of SVs consumed from the following five food groups: staple (grain-based such as rice, bread, and noodles), main (proteins, including meat, fish, eggs, and soy products), and side (vegetables, mushrooms, potatoes, and seaweed) dishes, dairy (milk, yogurt, and other dairy products), and fruits (whole fruits and 100% fruit juice).

Participants were familiarised with the concept of SVs and standard portion sizes to allow for approximate, subjective responses in the Tablet-based dietary survey. One SV was defined as determined by the MHLW and Ministry of Agriculture, Forestry and Fisheries in the JFGST [14, 15]. SVs could be logged in increments of 0.5 to capture fractional servings. The standard portion sizes were as follows: staple food, approximately 40 g of carbohydrates; side dishes, approximately 70 g of the main ingredients; main dishes: approximately 6 g of protein; dairy, approximately 100 mg of calcium; and fruits, approximately 100 g of the main ingredients.

In addition to dietary intake, participants recorded daily behaviours such as snack intake and meal patterns (e.g., presence or absence of breakfast, lunch, dinner, and sugary beverages). Details of the tablet questionnaire items and field definitions are provided in Fig A in S1 File.

#### Monitoring sleep and physical activity via wearable devices

Throughout the study period, all participants wore Oura Ring (Generation 2; Oura Health Oy, Oulu, Finland) and Fitbit Inspire2^™^ (FitBit Inc, San Francisco, CA) to obtain daily sleep and physical activity data. In particular, Fitbit-based basal metabolic rate (BMR) and total energy expenditure (TEE) values were used to calculate the physical activity level (PAL) according to the following formula: PAL = TEE/BMR to determine the recommended SV range in step2. Only the days with complete data from the Tablet, Oura Ring, and Fitbit were included in the analysis.

#### Daily self-reports and dietary score calculation

To evaluate daily dietary balance, two types of dietary scores were developed based on the JFGST. Both scores assess adherence to recommended SV ranges for the five food groups (Table 1).

**Table 1.**
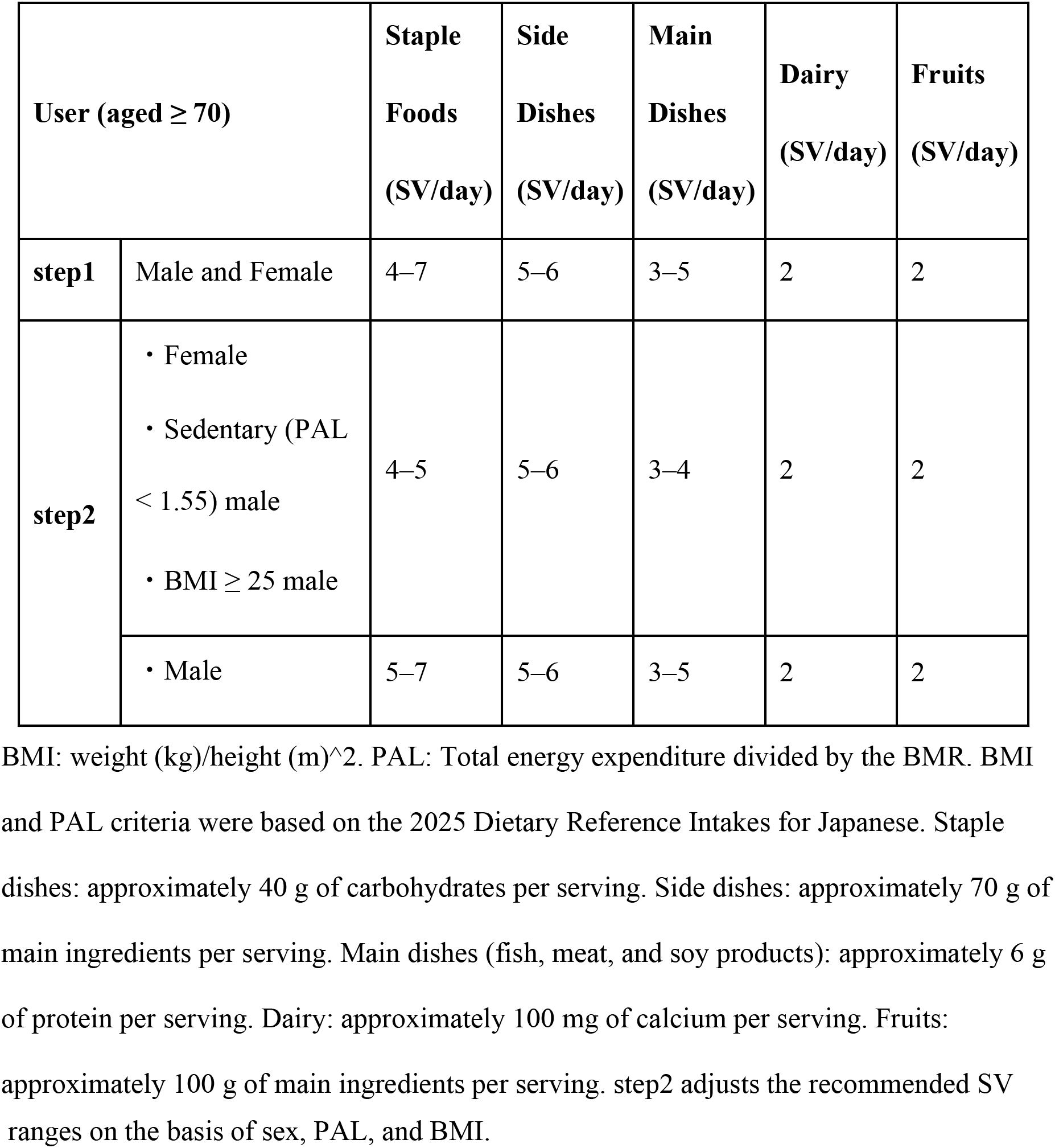
Japanese Food Guide’s recommended number of SVs for persons aged ≥70 years food-group and total-energy-wise.

| **User (aged ≥ 70)** |  | **Staple Foods (SV/day)** | **Side Dishes (SV/day)** | **Main Dishes (SV/day)** | **Dairy (SV/day)** | **Fruits (SV/day)** |
|---|---|---|---|---|---|---|
| **step1** | Male and Female | 4–7 | 5–6 | 3–5 | 2 | 2 |
| **step2** | ・Female<br>・Sedentary (PAL < 1.55) male<br>・BMI ≥ 25 male | 4–5 | 5–6 | 3–4 | 2 | 2 |
|  | ・Male | 5–7 | 5–6 | 3–5 | 2 | 2 |

BMI: weight (kg)/height (m)^2. PAL: Total energy expenditure divided by the BMR. BMI and PAL criteria were based on the 2025 Dietary Reference Intakes for Japanese. Staple dishes: approximately 40 g of carbohydrates per serving. Side dishes: approximately 70 g of main ingredients per serving. Main dishes (fish, meat, and soy products): approximately 6 g of protein per serving. Dairy: approximately 100 mg of calcium per serving. Fruits: approximately 100 g of main ingredients per serving. step2 adjusts the recommended SV ranges on the basis of sex, PAL, and BMI.

#### SV balance score (deduction-based method)

The SV balance score comprised two steps (Table 2).

**Table 2.**
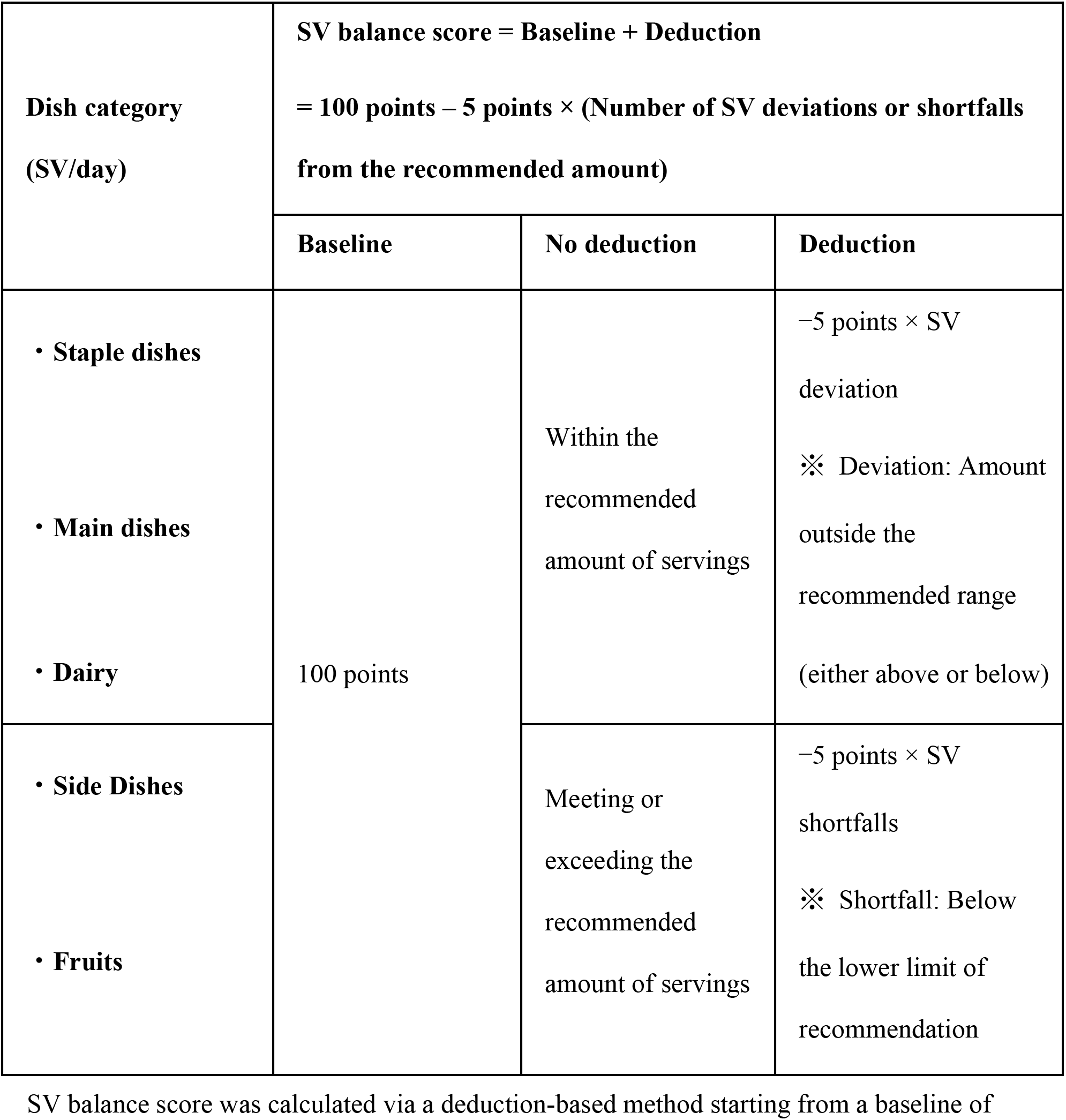
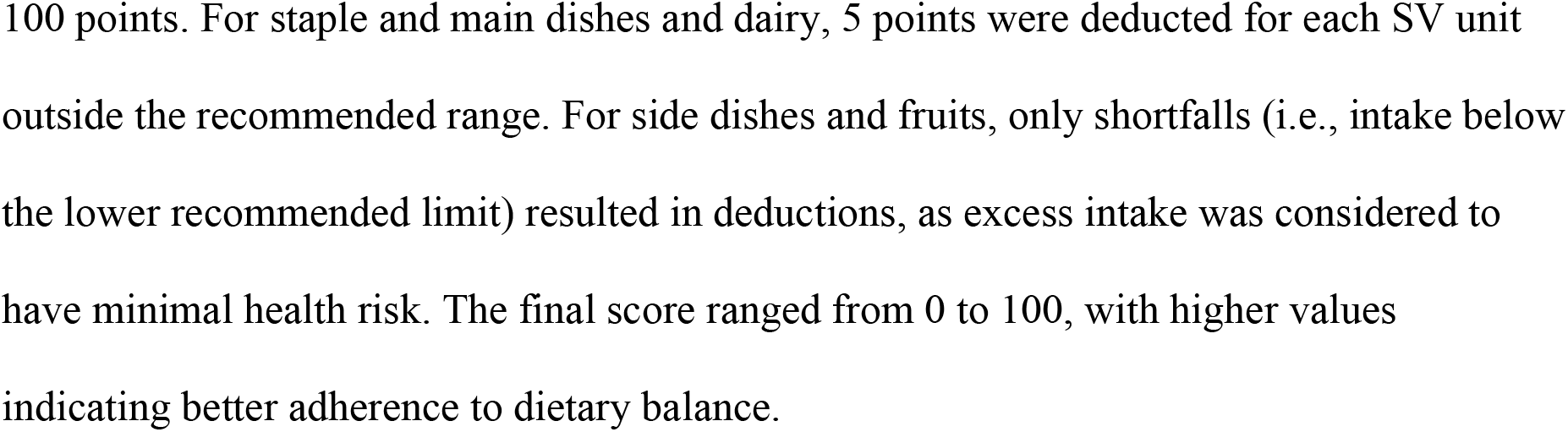
SV balance score method.

| **Dish category (SV/day)** | **SV balance score = Baseline + Deduction<br>= 100 points – 5 points × (Number of SV deviations or shortfalls from the recommended amount)** |  |  |
|  | **Baseline** | **No deduction** | **Deduction** |
|---|---|---|---|
| **・Staple dishes** | 100 points | Within the recommended amount of servings | −5 points × SV deviation |
| **・Main dishes** |  |  | ※ Deviation: Amount outside the recommended range |
| **・Dairy** |  |  | (either above or below) |
| **・Side Dishes** |  | Meeting or exceeding the recommended amount of servings | −5 points × SV shortfalls |
| **・Fruits** |  |  | ※ Shortfall: Below the lower limit of recommendation |

SV balance score was calculated via a deduction-based method starting from a baseline of 100 points. For staple and main dishes and dairy, 5 points were deducted for each SV unit outside the recommended range. For side dishes and fruits, only shortfalls (i.e., intake below the lower recommended limit) resulted in deductions, as excess intake was considered to have minimal health risk. The final score ranged from 0 to 100, with higher values indicating better adherence to dietary balance.

Step1 (basic version) used commonly recommended SV ranges for older adults aged ≥70 years (e.g., 4–7 SV/day for staple dishes and 3–5 SV/day for main dishes). The score started at 100 points, with deductions for intake deviation from the recommended range. Insufficient intake was determined as follows: deduction = 5 points × number of SV shortfalls. Any deduction was based on the distance to the lower cut-off, if the recommended amount was provided as a range. Excessive intake was determined as follows: deduction = 5 points × number of SV excesses. Any deduction was based on the distance to the higher cut-off, if the recommended amount was provided as a range. Intakes above the recommended range were not penalized for side dishes and fruits.

Step2 (individualised version) adjusted the recommended SV ranges using sex, PAL (Fitbit-based), and body mass index (BMI (kg/m^2^), calculated using height and weight collected at the initial visit). Based on the PAL categories in the 2025 version of the ‘Dietary Reference Intakes for Japanese’ [28], a PAL value of 1.55 was used as the reference when adjusting daily dietary intake level (i.e., the midpoint between ‘low’ (1.40) and ‘standard’ (1.70) for persons aged ≧75 years). Step2 was used as the primary score in subsequent analysis.

#### Kurotani score (proportion-based method)

The revised food guide score proposed by Kurotani et al. [7] was also calculated as a reference (see Table A in S1 File). Each food group was scored from 0 to 20, with a total maximum score of 100 points: intake within the recommended range, score = 20; below the recommended range, score = 20 × (intake ÷ lower limit); above the recommended range (for staple and main dishes and dairy), score = 20 - 20 × ((intake – upper limit) ÷ upper limit); and exceeding twice the upper limit, score = 0. No deduction was applied for the overconsumption of side dishes or fruits. Bland–Altman analysis was used to evaluate between-scoring method agreement (SV balance score step1 vs step2 and SV balance vs Kurotani scores).

#### Analytical approach and statistical methods

Fig. 1 illustrates an overview of the analytical process. The baseline questionnaire dataset (daily observations (obs.) = 2551) was used to evaluate data completeness (see Fig B in S1 File).

**Fig. 1.**
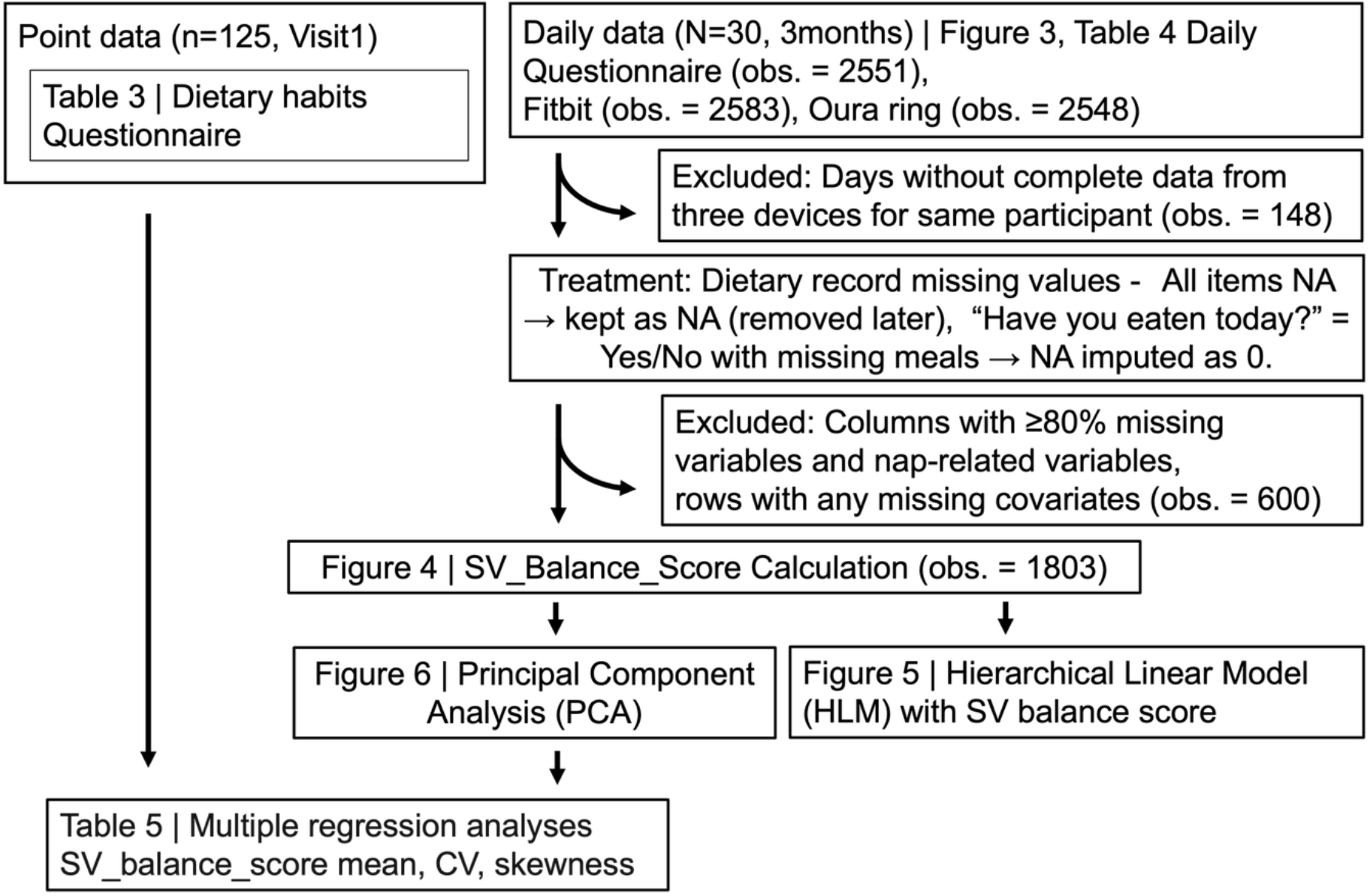
Overview of the analytical process. Daily data from 30 older adults were collected over 3 months via Fitbit Inspire2^™^, Oura Ring, and dietary questionnaires. Point data from the initial visit included physical measures and surveys. After quality control, 1803 valid daily records were retained.

Days without complete data from the Tablet, Fitbit, and Oura Ring were excluded (obs. = 148). For dietary records, days wherein all dietary items, including ‘Have you eaten today?’, the five meal categories (breakfast, lunch, dinner, snack, and sugary beverages), and five food-group SVs, was answered but some items were left blank, these entries were recoded to ‘0’ (structural zeros), as the Tablet device interface required participants to review all items each day. Columns with ≥80% missing values were removed, followed by the exclusion of rows with any remaining missing covariates (obs. = 600). Post-filtering, 1803 person-days remained, with a mean (± standard deviation (SD)) follow-up time of 60.1 (± 13.9) days/participant, and this dataset was used for all subsequent analyses. Original-scale variables were used for descriptive statistics, HLM, and MLR, whereas numeric variables were standardised using z scores for other multivariable and dimension-reduction analyses.

R version 4.5.0 was used for all analyses. lme4, lmerTest, car, Matrix, and irr were used for statistical modelling. Data manipulation and visualisation were performed using psych, dplyr, tidyr, magrittr, broom, BlandAltmanLeh, ggsci, and ggplot2. Statistical significance was considered as *p* < 0.05.

### Descriptive statistics

The Tablet-based number of SVs for staple, main, and side dishes, dairy, and fruits and Fitbit-based TEE, BMR, and PAL values were used for the descriptive statistics and density plots. Tablet compliance was calculated as the proportion of non-missing responses to the daily question ‘Have you eaten today (including sugary beverages)?’ relative to the total number of study days. Data from Fitbit and Oura Ring were not included in this analysis as these devices were used only on days when the Tablet data were available.

### Evaluation of feature importance in dietary score components

Linear mixed models (LMMs) were used to evaluate the contribution of each food group to the overall dietary score while accounting for individual-level variation [29]. Participant ID was modelled as a random effect, whereas the five food groups were treated as fixed effects (z score). Beta coefficients and *P*-values were calculated to assess the impact of each food group. Type II Wald chi-square test was additionally used to evaluate the significance of fixed effects [30]. To evaluate model fit, restricted maximum likelihood (REML), Akaike information criterion (AIC), and Bayesian information criterion (BIC) [31] were computed.

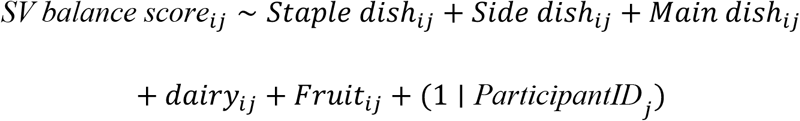

### Associations between dietary scores and behavioural indicators via HLM

To test whether higher daily dietary scores align with more desirable lifestyle patterns, day-level indicators from tablet and wearables were analysed.

1. Tablet (daily self-reports): Breakfast, lunch, dinner, sugary beverages, and snacks (whether each category was consumed); total SV intakes (sum of SVs across the five food groups); and SV zero counts (number of food groups with SV = 0, range 0–5).
2. Wearables (Fitbit and Oura Ring): Daily step count and 24-hour total sleep time (24h TST, which is the sum of the time of all sleep episodes ending on the same calendar day in min) as harmonised cross-device metrics.

Hierarchical linear models (HLMs) were used to evaluate the associations between daily dietary scores (SV balance score step2) and lifestyle indicators while accounting for repeated observations within participants [32]. For continuous outcomes, LMMs were applied, and intraclass correlation coefficients (ICC) were calculated. For binary outcomes (yes/no variables), Mixed-effects logistic regression models were applied, and variance partition coefficients (VPC) were calculated. In the HLM, the SV balance score step2 and Participant ID were treated as a fixed effect and random intercept, respectively, and the lifestyle indicators from the Tablet, Fitbit, and Oura Ring were used as dependent variables. For each dependent variable, the following model was constructed:

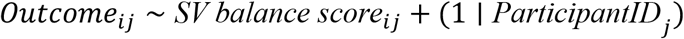

### Extraction of summary statistics and dimensionality reduction (principal component analysis)

For each participant, 12 summary statistics [33–35] were extracted from the daily SV balance score step2: mean, SD, SD of differences, CV, skewness, median, range, IQR, kurtosis, and ACF, with lags of 1, 7, and 14 days (Fig C in S1 File).

Principal component analysis (PCA) was performed on these summary statistics to examine their underlying dimensional structure and identify representative indices of longitudinal dietary patterns [36, 37]. PCA was evaluated using eigenvalues, proportion of variance explained, cumulative contribution rate, and factor loadings. Additionally, potential indicators were further assessed according to (1) informativeness (ability to capture informative variation), (2) interpretability (ease of understanding and clinical relevance), and (3) feasibility (applicability across diverse populations and study settings).

### Association analyses with summary statistics

The associations between the summary statistics extracted from the SV balance score step2 (via PCA) and the participants’ dietary habits were subsequently evaluated. Each summary indicator was treated as the dependent variable, and individual original scale characteristics were inputted as independent variables. Age, sex, and BMI were included as covariates in all models.

### Ethical considerations

This study conformed to the Declaration of Helsinki and all relevant national ethical guidelines. The Japan Conference of Clinical Research Institutional Review Board (JCCR) approved this study (Approval number: 426), and the research outline and study results are registered in the University Hospital Medical Information Network (UMIN) Clinical Trial Registration (ID: UMIN000045789; https://center6.umin.ac.jp/cgi-open-bin/ctr/ctr_view.cgi?recptno=R000052275). Participants were recruited between 20 August 2021 and 29 October 2021. All participants provided written informed consent before enrolment. Each participant understood that participation was voluntary, and that discontinuation was possible at any time regardless of reason, without subsequent disadvantage or unfavourable treatment.

## Results

### Participant characteristics

Table 3 summarises the baseline participant characteristics. Of the 30 participants, 16 participants (53%) were male, and 14 participants (47%) were female (mean ± SD age, 83.0 ± 3.5 years and mean ± SD BMI, 22.8 ± 2.8 kg/m²). The results of the questionnaire responses are summarised in Table B in S1 File.

**Table 3.** Participant characteristics.

| **Variable** | **Visit 1** |
|---|---|
| Age (years) [mean ± SD] | 83.0 ± 3.5 |
| Body mass index (kg/m<sup>2</sup>) [mean ± SD] | 22.8 ± 2.8 |
| Years of education (years) [mean ± SD] | 13.7 ± 2.5 |
| Annual income last year (10, 000 yen) [mean ± SD] | 296.5 ± 145.0 |
| Sex (%) |  |
| Male | 53.3 |
| Female | 46.7 |
| Past medical history (%) |  |
| Stroke | 3.3 |
| Hypertension | 60.0 |
| Heart disease | 16.7 |
| Diabetes | 16.7 |
| Dyslipidaemia | 40.0 |
| Gout | 13.3 |
| Fatty liver | 3.3 |
| Anaemia | 16.7 |

Demographic, lifestyle characteristics were assessed at baseline. Continuous variables are presented as mean ± standard deviation (SD) and categorical variables as percentages (%).

### Descriptive statistics

Fig. 2 and Table 4 present the descriptive statistics for dietary intake, PAL values, and dietary balance scores (N = 30; obs. = 1803). Overall, daily compliance rates for the Tablet (mean ± SD, 94.5 ± 5.1%) were consistently high across participants, with only minor variations observed.

**Fig. 2.**
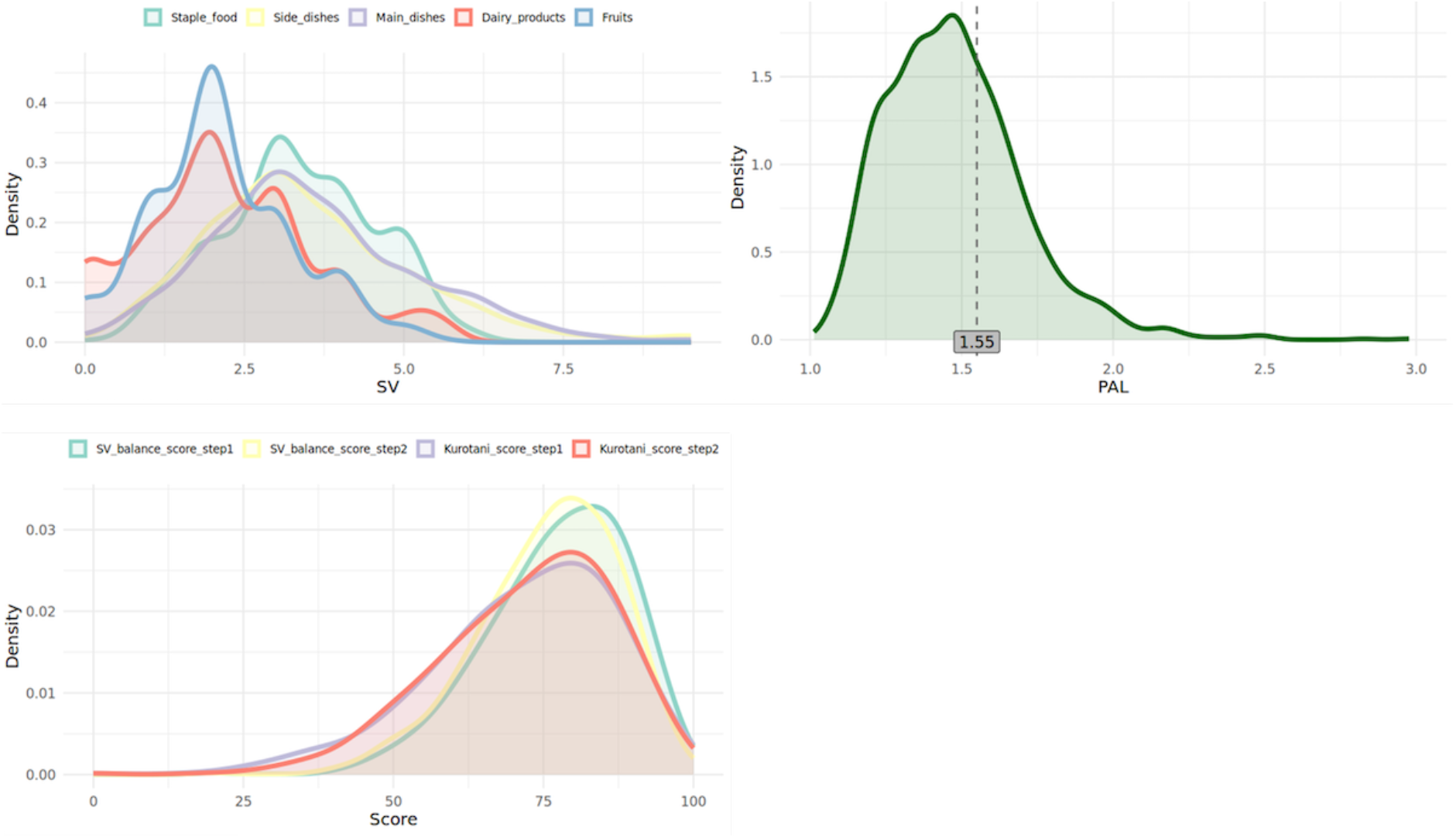
Density plots of SV, PAL, and dietary score based on the population-level daily data. (a) Daily SVs per food group recorded via the Tablet. (b) PAL calculated as TEE divided by the BMR (from Fitbit Inspire2^™^ data); the dashed line indicates the reference (PAL = 1.55) used for score adjustment in step2. (c) Distribution of the four dietary scores (SV balance vs Kurotani scores, SV balance step1 vs step2). SV, serving; PAL, physical activity level; TEE, total energy expenditure; BMR, basal metabolic rate.

**Table 4.** Descriptive statistics of daily SVs, PAL, and dietary scores (1803 person-days)

| **Variable** | **Mean ± SD** | **CV** | **median** | **IQR** | **min** | **max** |
|---|---|---|---|---|---|---|
| Staple dishes (SV) | 3.3 ± 1.2 | 0.36 | 3.0 | 1.5 | 0.0 | 7.5 |
| Side dishes (SV) | 3.5 ± 1.7 | 0.48 | 3.0 | 2.0 | 0.0 | 9.5 |
| Main dishes (SV) | 3.6 ± 1.6 | 0.45 | 3.0 | 2.0 | 0.0 | 9.5 |
| Dairy (SV) | 2.2 ± 1.4 | 0.61 | 2.0 | 1.5 | 0.0 | 5.5 |
| Fruits (SV) | 2.1 ± 1.1 | 0.52 | 2.0 | 1.5 | 0.0 | 5.5 |
| BMR | 1260.0 ± 310.0 | 0.25 | 1242.0 | 659.0 | 586.0 | 1677.0 |
| TEE | 1858.0 ± 530.0 | 0.29 | 1860.0 | 765.0 | 671.0 | 4600.0 |
| PAL | 1.5 ± 0.2 | 0.16 | 1.5 | 0.3 | 1.0 | 3.0 |
| SV balance score step1 | 77.4 ± 11.7 | 0.15 | 80.0 | 15.0 | 20.0 | 100.0 |
| SV balance score step2 | 75.8 ± 11.6 | 0.15 | 77.5 | 15.0 | 20.0 | 100.0 |
| Kurotani score step1 | 71.5 ± 15.5 | 0.22 | 73.7 | 21.0 | 0.0 | 100.0 |
| Kurotani score step2 | 72.1 ± 14.7 | 0.20 | 74.0 | 15.0 | 0.0 | 100.0 |

For each variable, mean ± SD, CV, median (IQR), and range are presented. Metrics include daily SVs, PAL, and four dietary scores (SV balance score, Kurotani score, and SV balance score steps 1 and 2). PAL was calculated as TEE/BMR based on Fitbit Inspire2™ data.

The mean ± SD daily intake, expressed in SVs, was 3.3 ± 1.2 for staple dishes, 3.5 ± 1.7 for side dishes, 3.6 ± 1.6 for main dishes, 2.2 ± 1.4 for dairy, and 2.1 ± 1.1 for fruits. Mean PAL was 1.5 ± 0.2. Density plots revealed that the PAL distribution was right-skewed, with a peak at approximately 1.45 (reference value, 1.55 [28]; indicated with a dashed line in Fig. 2). Mean SV balance score step1 was 77.4 ± 11.7, whereas that of step2 was slightly lower at 75.8 ± 11.6. Both scores demonstrated low variability (CV = 0.15).

A post-hoc check showed that the mean SV balance score step2 was similar between the filtered analytic dataset (obs. = 1803; 75.8 ± 11.6) and the unfiltered dataset (obs. = 2551; 75.8 ± 11.9).

For comparison, the Kurotani scores were 71.5 ± 15.5 (step1) and 72.1 ± 14.7 (step2) and slightly high variability (CV = 0.22 and 0.20, respectively). All scores ranged from 0 to 100 and were skewed towards higher values, with median values suggesting generally high adherence to dietary balance. However, the SV-based showed narrower and more concentrated distribution than the Kurotani scores (Fig. 2).

In addition, participant-level line plots illustrated daily score fluctuations (Fig. 3 and Fig D in S1 File). Scores varied across participants: some (e.g., Participants 11 and 24) maintained consistently high and stable scores, whereas others (e.g., Participants 6 and 27) exhibited greater fluctuation or lower overall values, and, notably, Participants 9, 20 and 29 had minimum scores on specific days, because of complete dietary omission. Furthermore, Fig D (in S1 File) also illustrated how individual food group scores aggregated to calculate the total dietary balance score.

**Fig. 3.**
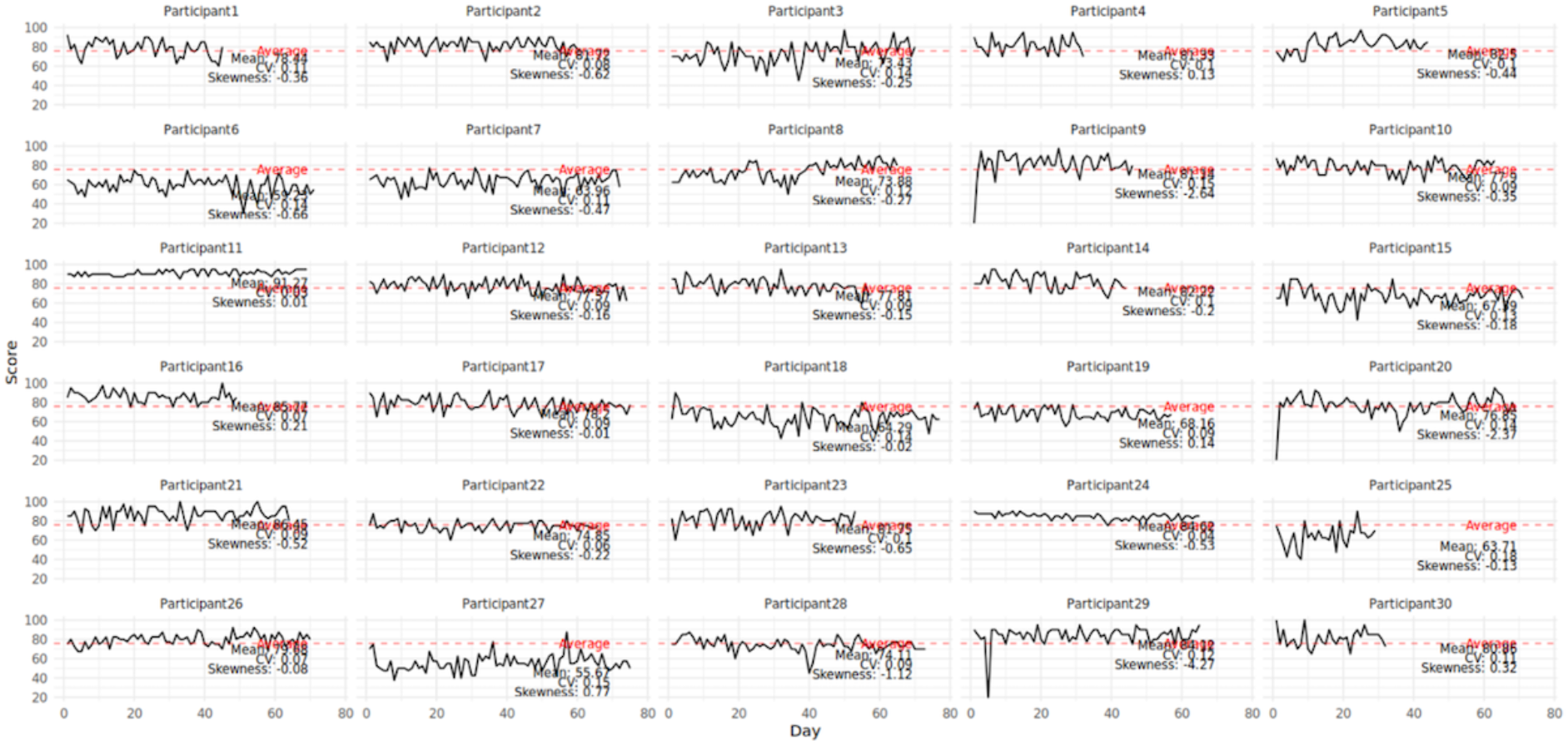
Time-series of scores across participants (N = 30, 1803 person-days) Line plots illustrate individual-level time series of daily dietary scores based on SV balance score step2. Each panel represents a participant, with days and scores on the x- and y-axes, respectively. The red dashed lines indicate the overall mean score across all participants. Summary statistics for each participant, including the mean, CV, and skewness, are displayed to highlight score characteristics over time. SV, serving; CV, coefficient of variation.

Bland–Altman analysis indicated small mean biases between the scoring methods (1.6 points for SV balance score step1 vs step2; 3.5 points for SV balance score step2 vs Kurotani score step2), with narrow limits of agreement (LoA = mean difference ± 1.96 × SD; Fig E in S1 File). Paired tests revealed that the mean differences were statistically different from zero.

### Evaluation of feature importance in dietary score components

Detailed LMM estimates for all food groups and model-fit statistics are presented in Table C in S1 File. For the SV balance score step2 (per 1-SD increase in each food-group variable) staple dishes (β = 4.597; 95% CI 4.154–5.040), side dishes (β = 5.915; 95% CI 5.455–6.374), and fruits (β = 2.491; 95% CI 2.075–2.907) demonstrated a positive and significant association, whereas main dishes (β = -0.191; 95% CI −0.611–0.228) and dairy (β = -0.216; 95% CI −0.765–0.333) did not have significant effects. For the Kurotani score step2, Fruit (β = 4.720; 95% CI 4.176–5.264) and side dishes (β = 4.674; 95% CI 4.073–5.275) remained influential, whereas staple dishes (β = 4.514; 95% CI 3.933–5.093) presented statistical significance, and dairy presented a smaller albeit significant contribution (β = 1.200; 95% CI 0.482–1.918). Fixed effects exhibited an overall similar association directionality, although the relative contributions varied by scoring algorithm. Furthermore, model fit statistics (AIC, BIC, and REML) were consistently lower for SV balance score step2 than for Kurotani score step2. Accordingly, the SV balance score step2 was selected for subsequent analyses.

### Associations between dietary scores and behavioural indicators via HLM

Fig. 4 and Table D in S1 File present the associations between the SV balance score step2 and the lifestyle indicators via HLM analysis, stratified by device type, whereas Table E in S1 File lists the descriptive statistics data of these variables.

**Fig. 4.**
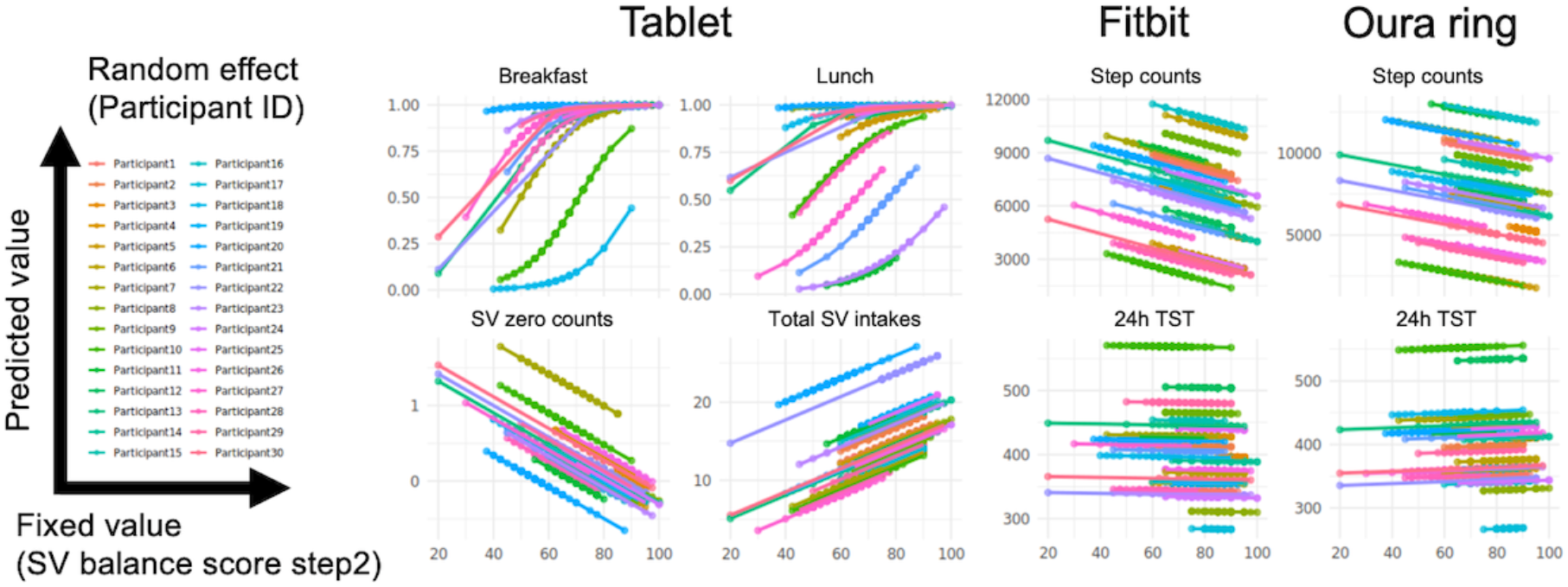
HLM of daily lifestyle metrics and SV balance scores: questionnaire and wearables (1803 person-days) Eleven indicators from dietary logs (Tablet) and wearables (Fitbit Inspire2^™^ and Oura Ring) were analysed using HLMs. SV balance score step2 was modelled as a fixed effect, with Participant ID as a random intercept. Each panel shows regression lines per participant, with SV balance score step2 and predicted values on the x- and y-axes, respectively. All tested results are summarised in Table D in S1 File. **Tablet-derived indicators**: Breakfast and lunch: whether breakfast/lunch was consumed (1 = Yes, 0 = No), SV zero counts, total SV intakes. **Fitbit/Oura Ring-derived indicators**: Step counts, 24h TST. SV, serving; HLM, hierarchical linear modelling; 24h TST, 24-hour total sleep time

In HLM, per +1 SV balance score step2, the outcome changed by breakfast (OR 1.105; 95% CI 1.075–1.137), lunch (OR 1.067; 95% CI 1.042–1.092), dinner (OR 1.086; 95% CI 1.055–1.118), and total SV intake (β = 0.149; 95% CI 0.138–0.160) each exhibited a positive association. Sugary beverages also demonstrated a small albeit significant positive association (OR 1.024; 95% CI 1.003–1.044) with per +1 SV balance score step2. Conversely, SV zero count was inversely associated (β = −0.021; 95% CI −0.023 to −0.019), and snacks were not significantly associated (*p* = 0.264) with per +1 SV balance score step2. Step counts were inversely associated with the score for both devices: Fitbit (β = −40.500; 95% CI −58.689 to −22.311) and Oura Ring (β = −30.000; 95% CI −47.679 to −12.321), whereas 24h TST demonstrated no significant association (Fitbit *p* = 0.720 and Oura Ring *p* = 0.284) with per +1 SV balance score step2.

### Extraction of summary statistics and dimensionality reduction via PCA

Fig. 5 presents the results of the PCA applied to 12 summary statistics extracted from the daily SV balance score step2 data across all participants. The first two principal components (PC1 and PC2) accounted for 41.8% and 22.3% of the total variance, respectively.

**Fig. 5.**
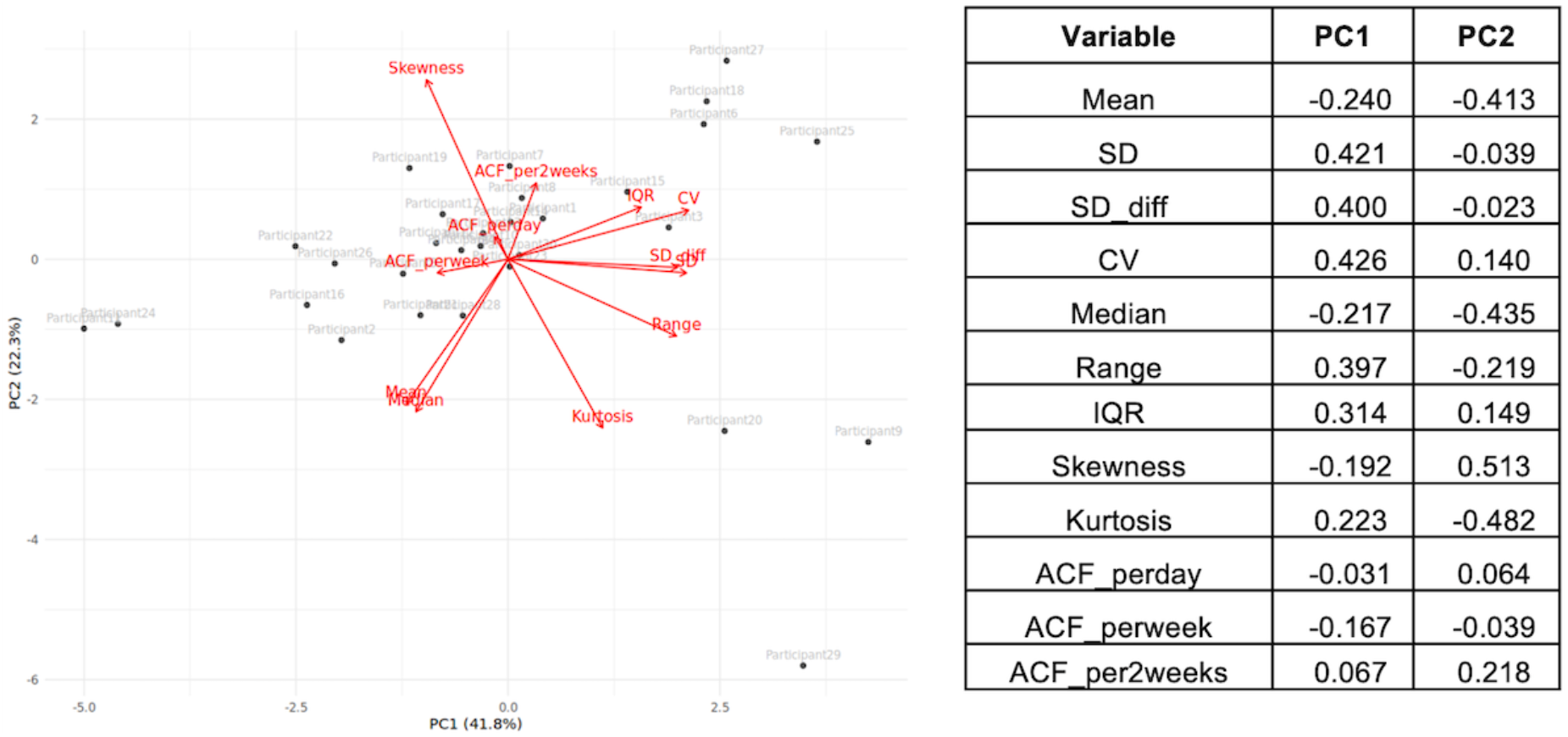
PCA application to the summary statistics of the SV balance score. PCA was conducted to reduce the dimensionality of the 12 statistical indicators extracted from the SV balance score step2 time-series data. The biplot visualises the contribution of each variable to the first two PCs (PC1 = 41.8%, PC2 = 22.3%), indicating their role in characterising score dynamics across participants. Variables such as the mean, CV, and skewness exhibited relatively strong loadings and were selected for further analysis as informative indicators. The accompanying Fig. 5 lists the loading values for each variable on PC1 and PC2. SV, serving; PCA, principal component analysis; PC, principal component; CV, coefficient of variation

PC1 was characterised by variability-related metrics, with high positive loadings for CV (0.43), SD (0.42), SD of differences (0.40), and range (0.40). PC2 was characterised by shape-related metrics, with high positive loadings for skewness (0.51) and negative loadings for kurtosis (–0.48). Based on these results and the predefined selection criteria, mean, CV, and skewness were selected as representative indicators of summary statistics for use in subsequent analyses, as they collectively reflect overall dietary tendency, variability standardised by the mean, and influence of occasional extreme values, respectively. Alternative indicators such as median, range, or kurtosis were not selected because of limitations in comparability, sensitivity to outliers, or interpretability.

### Association analysis between summary statistics and participant characteristics

MLR analyses examined associations with participant characteristics. The results of the regression analyses are summarised in Table 5 and Table F in S1 File.

**Table 5.** MLR analyses between dietary score features and participant dietary habits at visit 1 (N = 30)

| **Variable (Unit)** | **SV balance score** |  | **SV balance score CV** |  | **SV balance score Skewness** |  |
|  | **β, 95% CI** | ***P*-value** | **β, 95% CI** | ***P*-value** | **β, 95% CI** | ***P*-value** |
|---|---|---|---|---|---|---|
| Set time frame for eating each day (%, Yes = 1, No = 0) | 9.436 (−2.210, 21.082) | 0.125 | −0.047 (−0.097, 0.003) | 0.079 | −0.044 (−1.644, 1.555) | 0.957 |
| Skip breakfast three or more times in a week<br>(%, Yes = 1, No=0) | −9.782 (−18.943, −0.621) | 0.047 | 0.048 (0.008, 0.087) | 0.025 | 0.323 (−0.971, 1.616) | 0.629 |
| Eat dinner within 2 h of going to bed 3 or more times in a week (%, Yes = 1, No = 0) | −3.831 (−12.550, 4.888) | 0.397 | 0.038 (0.002, 0.074) | 0.048 | 0.017 (−1.141, 1.174) | 0.978 |
| Eat faster than your peers (Slow = 1, Normal = 2, Fast =3) | −0.099 (−4.766, 4.567) | 0.967 | 0.007 (−0.013, 0.027) | 0.486 | −0.656 (−1.210, −0.102) | 0.029 |
| Habitually snack between meals (%, Yes = 1, No = 0) | 4.092 (−1.726, 9.911) | 0.180 | −0.011 (−0.037, 0.015) | 0.420 | −0.084 (−0.873, 0.706) | 0.837 |
| Eat a balanced diet<br>(%, Yes = 1, No = 0) | 8.990 (−2.326, 20.305) | 0.132 | −0.055 (−0.102, −0.008) | 0.031 | 0.858 (−0.656, 2.372) | 0.277 |
| Habitually consume sugary beverages (%, Yes = 1, No = 0) | 0.562 (−5.607, 6.73) | 0.860 | 0.003 (−0.024, 0.03) | 0.806 | −0.607 (−1.379, 0.165) | 0.136 |
| Eat foods with plenty of salt or strong seasonings (%, Yes = 1, No = 0) | 3.730 (−1.906, 9.366) | 0.206 | −0.024 (−0.048, −0.001) | 0.054 | −0.505 (−1.241, 0.231) | 0.19 |
| Eat fish once a day<br>(%, Yes = 1, No = 0) | 2.683 (−3.422, 8.788) | 0.397 | −0.011 (−0.038, 0.015) | 0.408 | −0.314 (−1.116, 0.487) | 0.45 |
| How often do you eat vegetables (Less than once a day = 1, 1–2 times a day = 2, Almost every day = 3) | 0.129（−4.368, 4.626） | 0.956 | −0.003（−0.022, 0.017） | 0.793 | 0.270（−0.309, 0.849） | 0.37 |
| Eat fruit once a day<br>(%, Yes = 1, No = 0) | 7.811 (1.714, 13.909) | 0.019 | −0.032 (−0.059, −0.005) | 0.030 | 0.170 (−0.720, 1.061) | 0.711 |
| How often do you eat out* | - | - | - | - | - | - |
| How often do you use side dishes from supermarkets and convenience stores (Less than once a week = 1, 2–6 times a week = 2) | 7.349(−3.888, 18.586) | 0.212 | −0.006(−0.057, 0.045) | 0.817 | −1.898(−3.221, −0.574) | 0.001 |

MLR analyses were performed (N = 30) to examine the associations between dietary score features and participants’ characteristics. The SV balance score mean, CV, and skewness were each used as dependent variables. Each characteristic was entered as an independent variable, with age, sex, and BMI included as covariates. For each model, the regression coefficient (β), 95% CI, and *P*-value are reported. \*Excluded from regression analyses due to zero variance.

Several dietary questionnaire items were associated with mean, CV, and skewness. Positive associations were observed for CV with ‘Skip breakfast three or more times a week’ (β = 0.048; 95% CI 0.008−0.087) and ‘Eat dinner within 2 h of going to bed 3 or more times a week’ (β = 0.038; 95% CI 0.002−0.074) and for mean score with ‘Eat fruit once a day’ (β = 7.811; 95% CI 1.714−13.909), whereas inverse associations were observed for mean score with ‘Skip breakfast three or more times a week’ (β = −9.782; 95% CI −18.943 to −0.621); CV with ‘Eat a balanced diet’ (β = −0.055; 95% CI −0.102 to −0.008) and with ‘Eat fruit once a day’ (β = −0.032; 95% CI −0.059 to −0.005); and skewness with ‘Eat faster than your peers’ (β = −0.656; 95% CI −1.210 to −0.102) and with ‘Use of side dishes and boxed lunches from supermarkets and convenience stores’ (β = −1.898; 95% CI −3.221 to −0.574).

## Discussion

This study developed a simple, daily dietary scoring method, the SV balance score, and examined its functions in real-world settings. Furthermore, preliminary tests of the three a priori hypotheses were conducted: (1) contributions and potential shortfalls/excesses across food groups, (2) associations between daily scores and lifestyle indicators, and (3) summary statistics derived from longitudinal daily dietary scores and their associations with participant characteristics. The results indicated that higher dietary scores co-occurred with more regular eating and broader coverage across food groups, whereas lower scores aligned with less desirable lifestyle factors.

The SV balance score was designed as a simple daily measure based on the five major food groups of the JFGST. Unlike the original Kurotani score, snack and alcohol intake were excluded from the score because these items are prone to underreporting in self-recorded dietary data [38, 39], while total energy intake was excluded to simplify daily evaluation and focus on food-group balance. Notably, Tablet compliance was consistently high (94.5%) supporting the feasibility of sustained daily recording. Compared with prior FFQ-based surveys, side dish intake has remained relatively low, whereas fruit and dairy intake have remained high [40, 41]. However, the food-group SVs were self-reported, and should therefore be considered approximate estimates, and formal validation against established dietary assessment methods remains necessary. In addition, the score did not capture total energy intake, discretionary foods, or other aspects of dietary behaviour such as meal timing, eating speed and order, degree of food processing, functional ingredients, and nutrient composition [42–49]. Thus, a high score does not necessarily indicate an overall healthy diet, and these unmeasured factors should be considered when interpreting the score. Future studies should validate the score against established methods such as the FFQ, BDHQ, or 24-hour recall.

To evaluate the score structure, the contribution of each food group was assessed via LMMs. Staple and side dishes and fruits as significant contributors to high scores. Compared with the Kurotani score, the SV balance score step showed more favourable model fit indices. Bland–Altman analysis showed only small mean differences between the scoring methods (1.64 and 3.53 points on a 0–100 scale), with narrow LOAs. Although paired tests detected differences from zero, their magnitudes were small relative to the scoring range. together with the strong correlations between scores, these findings indicate that the different procedures captured dietary balance in a largely consistent manner.

HLM analyses revealed that each 1-point increase in the daily dietary score was associated with higher odds of consuming three meals (OR 1.067–1.105), greater total SV intake (β = 0.149), and fewer zero-intake food groups (β = -0.021), indicating that higher scores reflect more regular eating patterns and broader coverage across food groups. Effects on sugary beverages and snacks were slight and unclear. Regarding physical activity, step counts exhibited a slight inverse association with scores across both devices (β ≈ −30 to −40 steps/point), albeit minimal commonly cited clinically important differences [50–52]. In addition, 24h TST (including naps) revealed no significant association. Many indicators showed ICC/VPC ≥0.10, indicating non-negligible between-person variance and suggesting that the observed associations reflect habitual tendencies [53, 54]. Although the estimates were derived from unadjusted random-intercept models, these findings provide preliminary evidence that a daily integrated score can characterise day-level patterns in older adults. Whilst the relationships among diet, physical activity, and sleep have been widely acknowledged [55–58], few studies have examined these relationships using day-level data. Therefore, the SV balance score, and its use, may yield additional insights.

Moreover, PCA indicated that the score components could be broadly represented by two components, variability and distributional shape, explaining 64.1% of the total variance. Guided by this structure, the daily score was summarised with the three descriptors of mean, CV, and skewness, thus providing a more robust, interpretable, and scalable framework. Conventional dietary assessment methods such as FFQ/DHQ/BDHQ, which rely on long-term recall to estimate usual (habitual) intake and repeated 24-hour recalls combined with statistical modelling to estimate intake distributions—are operationally burdensome and often impractical for prolonged daily monitoring in free-living settings [1, 2, 42, 59, 60]. Accordingly, CV and skewness may constitute complementary day-level markers that capture within-person variability and asymmetry not reflected by average-based summaries. Nevertheless, the remaining 35.9% of the variance suggests that future research should explore additional time-series features.

This study examined the associations of both mean dietary score and its CV and skewness with participant characteristics. The analysis was exploratory and did not aim to infer causality. Adjustments were limited to age, sex, and BMI to minimise risk of overfitting given the modest sample size (N = 30). The mean values of SV balance score were significantly lower for participants who skipped breakfast three or more times/week and significantly greater for those who reported daily fruit intake, suggesting that favourable dietary behaviours were consistent with higher scores. Conversely, the CV of the SV balance score was lower among participants who reported daily fruit intake or adherence to a balanced diet and higher among those who frequently skipped breakfast or had late-night dinners. Skewness was significantly lower among participants who reported eating faster than their peers or those who frequently relied on supermarket- or convenience-store-bought side dishes. These findings suggest that mean, variability, and asymmetry in dietary balance scores may be associated with dietary habits. However, because skewness was strongly influenced by the presence of occasional low-score days, and the results depended heavily on a few participants, its stability as an indicator warrants further evaluation.

Overall, beyond the mean SV balance score, distributional characteristics such as CV and skewness derived from continuous daily records may provide complementary, day-level insights into associations between dietary habits. Considering both variability and asymmetry, rather than relying solely on mean values, could improve interpretation of diet−health associations. However, the present findings stem from an exploratory, 3-month prospective study involving only 30 relatively healthy, community-dwelling adults aged ≥80 years. The observational nature and small sample size precluded adjustment for confounders, thus preventing conclusions about the direction or robustness of the causal relationships. Larger, longer-duration studies that incorporate confounder adjustment should validate whether variability-based indicators add value beyond mean-based summaries.

## Conclusion

This study developed the SV balance score, a simple method to quantify daily dietary balance, and demonstrated that it functions in a real-world setting among community-dwelling older adults. The results indicated that higher dietary scores co-occurred with more regular eating and broader coverage across food groups, whereas lower scores aligned with less desirable lifestyle factors. The SV balance score may offer a practical framework for continuous dietary monitoring and for applied studies that leverage score-based feedback in real-life settings. Future studies with larger cohorts should confirm validity and explore its broader applicability in nutritional research and personalised health care.

## List of abbreviations

24h TST: 24-hour total sleep time
AIC: Akaike information criterion
ANOVA: analysis of variance
BDHQ: Brief-type DHQ
BIC: Bayesian information criterion
BMI: body mass index
BMR: basal metabolic rate
CI: confidence interval
CV: coefficient of variation
DHQ: Diet History Questionnaire
FFQ: Food Frequency Questionnaire
HLM: hierarchical linear modelling
ICC: intraclass correlation coefficients
IQR: interquartile range
JFGST: Japan Food Guide Spinning top
LMM: linear mixed model
LOA: limits of agreement
MHLW: Ministry of Health, Labour and Welfare
MLR: multiple linear regression
OR: odds ratio
PAL: physical activity level
PCA: principal component analysis
REML: Restricted maximum likelihood
RMSE: root mean square error
SD: standard deviation
SV: serving
TEE: total energy expenditure
VPC: variance partition coefficients

## Declarations

### • Ethics approval and consent to participate

The Japan Conference of Clinical Research Institutional Review Board (JCCR) approved the study (Approval number 426), and the research outline and results are registered in the University Hospital Medical Information Network Clinical Trial Registration (ID: UMIN000045789, 2021/10/18 was initial registration day.) https://center6.umin.ac.jp/cgi-open-bin/ctr/ctr_view.cgi?recptno=R000052275.

Written informed consent was obtained from all participants after providing detailed explanations of the study’s objectives, procedures, and their right to withdraw at any time without penalty. The participants received wearable devices and a Tablet device as part of their participation.

### • Consent for publication

Not applicable.

### • Availability of data and materials

Individual-level data cannot be made publicly available due to participant privacy stipulations in accordance with ethical guidelines. Additionally, the written informed consent obtained from participants does not include provisions for public sharing of data. Qualified researchers may request access to aggregated data, subject to reasonable request and approval, through Precision Health, Department of Bioengineering, Graduate School of Engineering, The University of Tokyo, 7-3-1 Hongo, Bunkyo-ku, Tokyo 113-8656, Japan (telephone: +81-3-5841-4737).

### • Authors’ contributions

HY and AKS conceptualised the study. AKS documented the required documents and completed the procedures for conducting the clinical study. TS and AKS provided the dataset. HY analysed the data and drafted the manuscript. HY, TS, U-iC, and AKS interpreted the results. TS, U-iC, and AKS critically revised the manuscript. All authors have read and approved the final manuscript.

### • Acknowledgments

We thank all staff members at Precision Health, Department of Bioengineering, Graduate School of Engineering, The University of Tokyo, for their extensive efforts and invaluable assistance in the conduct of the study. In particular, we are grateful to Kayoko Yajima for her contributions to dataset management. The authors wish to thank the Tokyo Center Clinic, Medical Corporation Chiseikai, Tokyo Japan for conducting this study.

## Supporting information (S1 File)

- Fig A. Content of the tablet-based daily questionnaire
- Table A. Food Guide Score Method
- Fig B. Data compliance for the Tablet data by participants (N = 30; obs. = 2551)
- Fig C. Statistical indicators used to characterise the daily SV balance score patterns
- Table B. Participant characteristics
- Fig D. Time-series of scores across participants (N = 30; 1803 person-days)
- Fig E. Agreement between different dietary scoring methods assessed by Bland‒Altman analysis
- Table C. Variable importance in the SV category: β coefficients from the LMM
- Table D. HLM of daily lifestyle metrics and the SV balance score from the questionnaire and wearables (1803 person-days)
- Table E. Descriptive statistics of daily lifestyle metrics
- Table F. Multiple regression analyses between the SV balance score, CV, skewness, and participant characteristics from the questionnaire at visit 1 (N = 30)

