## Supplementary material for "Development of a daily dietary scoring system and its relationship with the characteristics of older adults: A prospective study": S1 File. Supplementary figures and tables

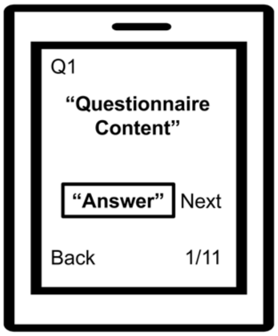

| Questionnaire content | Answer |
| --- | --- |
| **Have you eaten today? (including sugary drinks)** | Yes, No |
| **Please tell me what kind of meals you had today. Breakfast** | Yes, No |
| **Please tell me what kind of meals you had today. Lunch** | Yes, No |
| **Please tell me what kind of meals you had today. Dinner** | Yes, No |
| **Please tell me what kind of meals you had today. Snack** | Yes, No |
| **Please tell me what kind of meals you had today. Sweet drinks** | Yes, No |
| **How much staple food did you consume today?**<br>Please refer to the following and answer the total amount for the day.<br>1 small bowl of rice = 1 unit, Medium-sized rice = 1.5 units (counted as 1.5 for 1 serving), Large-sized rice = 2 units (counted as 2 for 1 serving),<br>Donburi dishes (including curry) = 2 units, Bread = 1 unit, Japanese noodles (soba, udon) = 2 units, Ramen = 2 units, Spaghetti = 2 units, Other (cereals, etc.) = 1 unit | 0.0-9.5 |
| **How many servings of side dishes (vegetables, seaweed, mushrooms, potatoes, etc.) did you consume today?**<br>Please refer to the following guide for the total amount for one day.<br>Vegetable salad = 1 unit, Miso soup with lots of ingredients = 1 unit, Small vegetable side dish = 1 unit, Stir-fried vegetables = 2 units, Simmered vegetables = 2 units, Vinegared dishes or blanched greens (Ohitashi) = 1 unit, Croquette = 2 units, Other (vegetable soup, etc.) = 1 unit | 0.0-9.5 |
| **How many servings of main dishes (fish, meat, soybeans, etc.) did you consume today?**<br>Please refer to the following guide for the total amount for one day.<br>Omelette = 2 units, Grilled fish = 2 units, Dumplings = 2 units, Tempura = 2 units, Hamburger/ginger pork = 3 units, Fried egg = 1 unit, Natto/chilled tofu = 1 unit, Others (fried chicken, tonkatsu, etc.) = 3 units | 0.0-9.5 |
| **How many servings of dairy products did you consume today?**<br>Please refer to the following guide for the total amount for one day.<br>Cheese = 1 unit, One cup of yogurt = 1 unit, One cup of milk = 2 units, Others = 1 unit | 0.0-9.5 |
| **How much fruit did you eat today?**<br>Please refer to the following guide for the total amount for one day.<br>One tangerine = 1 unit, Half an apple = 1 unit, One banana = 1 unit, Half a pear = 1 unit, One persimmon = 1 unit, Half a bunch of grapes = 1 unit, One peach = 1 unit, Others = 1 unit | 0.0-9.5 |

**Fig A. Content of the tablet-based daily questionnaire.**

Participants recorded daily dietary intake using a tablet-based questionnaire. The user interface (top) and the questionnaire items with field definitions (bottom) are shown. Participants reported the number of (servings) SVs consumed from five food groups (staple foods, main dishes, side dishes, dairy products, and fruits) in 0.5-SV increments. In addition, participants recorded meal patterns (breakfast, lunch, and dinner) and the intake of snacks and sugar-sweetened beverages (yes/no). SV definitions and standard portion sizes followed the Japanese Food Guide Spinning Top (JFGST).

**Table A**. Food guide score method

| **Food group (SV/day)** | **Kurotani score = 5 dish category ×<br>{20 × (consumption/lower limit) or ((consumption – upper limit)/upper limit)}** | | |
| --- | --- | --- | --- |
| | **20 points** | **0–20 points** | |
| | | **Less than recommendation** | **More than recommendation** |
| **・Staple dishes**<br>**・Main dishes**<br>**・Dairy** | Within the recommended number of SVs | 20 × (Consumed amount)/(Lower limit of recommended amount) | 20 - 20 × ((Consumed amount - Upper limit of recommended amount))/(Upper limit of recommended amount)<br>※If > 2 × upper limit, score = 0 |
| **・Side dishes**<br>**・Fruits** | Within the recommended number of SVs | 20 × (Consumed amount)/(Lower limit of recommended amount) | 20 |

The Kurotani score was based on the revised food guide score proposed by Kurotani et al. [7]. Each of the five food groups was scored from 0 to 20 points on the basis of adherence to recommended serving ranges, yielding a total score from 0 to 100.

For staple and main dishes and dairy, points were deducted when intake was below the lower limit or exceeded twice the upper limit. No deductions were applied for the excess intake of side dishes and fruits, as their overconsumption posed minimal health risks.

Note: Criteria related to total energy intake, snack-derived energy percentage, and alcohol consumption, originally included in the Kurotani score, were excluded in this study to simplify daily assessment and improve feasibility.

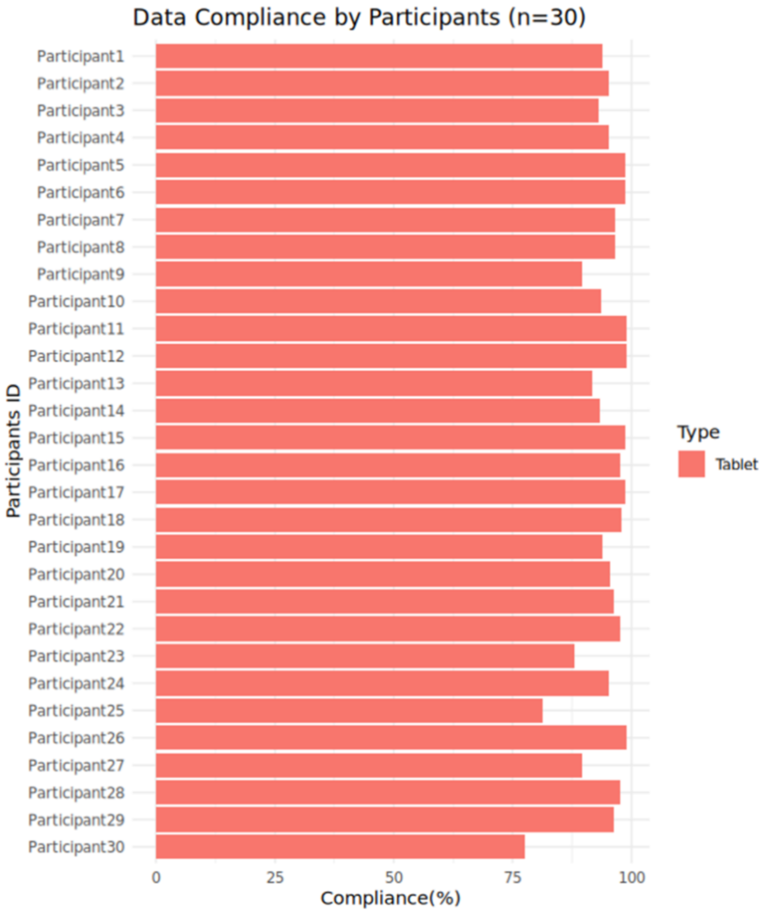

**Fig B.** Data compliance for the Tablet data by participants (N = 30; obs. = 2551)

Person-level data compliance rates (%) for daily records obtained from tablet-based dietary self-reports. Compliance with the Tablet was calculated as the percentage of non-missing responses to the daily question ‘Have you eaten today (including sugary beverages)?’ over the total number of study days. Overall, participants demonstrated high compliance, supporting the validity of the dataset used in subsequent analyses.

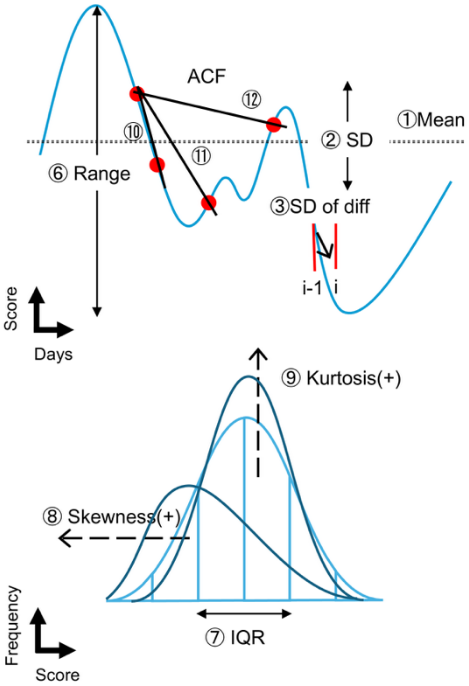

| No. | Indicator | Meaning (Interpretation) | Formula |
| --- | --- | --- | --- |
| ① | Mean | Average level of the score | $\mu = \frac{1}{n}\sum_{i=1}^{n} x_i$ |
| ② | Standard Deviation (SD) | Overall variability of the score | $SD = \sqrt{\frac{1}{n}\sum_{i=1}^{n}(x_i - \mu)^2}$ |
| ③ | SD of Difference | Day-to-day instability (fluctuation) | $SD\Delta = \sqrt{\frac{1}{n-1}\sum_{i=2}^{n}(x_i - x_{i-1})^2}$ |
| ④ | Coefficient of Variation (CV) | Relative variability compared to the mean | $CV = \frac{SD}{\mu}$ |
| ⑤ | Median | Central value of the score | - |
| ⑥ | Range (Max − Min) | Difference between maximum and minimum values | $max(x) - \min(x)$ |
| ⑦ | Interquartile Range (IQR) | Spread of the middle 50% of values | $Q_3 - Q_1$ |
| ⑧ | Skewness | Asymmetry of the distribution | $\frac{1}{n}\sum_{i=1}^{n}\left(\frac{x_i - \mu}{SD}\right)^3$ |
| ⑨ | Kurtosis | Peakedness (sharpness) of the distribution | $\frac{1}{n}\sum_{i=1}^{n}\left(\frac{x_i - \mu}{SD}\right)^4$ |
| ⑩ | ACF lag-1 | Similarity with the value 1 day before | $\mathrm{ACF}(1) = cor(x_t, x_{t-1})$ |
| ⑪ | ACF lag-7 | Similarity with the value 7 days before (weekly cycle) | $\mathrm{ACF}(7) = cor(x_t, x_{t-7})$ |
| ⑫ | ACF lag-14 | Similarity with the value 14 days before (biweekly cycle) | $\mathrm{ACF}(14) = cor(x_t, x_{t-14})$ |

**Fig C.** Statistical indicators used to characterise the daily SV balance score patterns

Twelve statistical indicators were calculated to characterise person-level summary statistics of the SV balance score, including central tendency, variability, distribution shape, and temporal structure.

① mean (score level), ② standard deviation (SD) (overall variability), ③ SD of difference (day-to-day fluctuation), ④ coefficient of variation (CV) (relative variability), ⑤ median (central value), ⑥ range (max–min), ⑦ interquartile range (IQR), ⑧ skewness (asymmetry), ⑨ kurtosis (sharpness), and ⑩–⑫ autocorrelation functions (ACF) with lags of 1, 7, and 14 days, representing daily, weekly, and biweekly similarity in score patterns.

The right-hand panel provides interpretations and formulas for each metric. These indicators were later used in the principal component analysis (PCA) to extract representative summary features.

**Table B**. Participant dietary habits

| **Variable** | Visit 1 |
| --- | --- |
| **Set time frame for eating each day (%)** | |
| Yes | 93.3 |
| No | 6.7 |
| **Skip breakfast three or more times in a week (%)** | |
| Yes | 10.0 |
| No | 90.0 |
| **Eat dinner within 2 h of going to bed 3 or more times in a week (%)** | |
| Yes | 13.3 |
| No | 86.7 |
| **Eat faster than your peers (%)** | |
| Fast | 20.0 |
| Normal | 60.0 |
| Slow | 20.0 |
| **Habitually snacking between meals (%)** | |
| Yes | 50.0 |
| No | 50.0 |
| **Eat a balanced diet (%)** | |
| Yes | 93.3 |
| No | 6.7 |
| **Habitually consume sugary beverages (%)** | |

| | |
| --- | --- |
| Yes | 30.0 |
| No | 70.0 |
| **Eat foods with plenty of salt or strong seasonings (%)** | |
| Yes | 53.3 |
| No | 46.7 |
| **Eat fish once a day (%)** | |
| Yes | 50.0 |
| No | 50.0 |
| **How often do you eat vegetables (%)** | |
| Eat very little | 0.0 |
| Less than once a day | 10.0 |
| 1–2 times a day | 40.0 |
| Almost in every meal | 50.0 |
| **Eating fruit once a day (%)** | |
| Yes | 76.7 |
| No | 23.3 |
| **How often do you eat out (%)** | |
| Less than once a week | 100.0 |
| 2–6 times a week | 0.0 |
| Once a day | 0.0 |
| ≥ 2 times a day | 0.0 |
| **How often do you use side dishes and boxed lunches from supermarkets and convenience stores (%)** | |

| | |
| --- | --- |
| Less than once a week | 93.3 |
| 2–6 times a week | 6.7 |
| Once a day | 0.0 |
| ≥ 2 times a day | 0.0 |

Dietary habits were assessed via a self-administered questionnaire on daily eating time frame, breakfast skipping, dinner timing, eating speed, snacking, balanced diet intake, sugary beverage consumption, salty/strongly seasoned food preference, daily fish intake, vegetable and fruit consumption, frequency of eating out, and use of ready-made meals.

Continuous variables are presented as the mean ± SD and categorical variables as percentages (%).

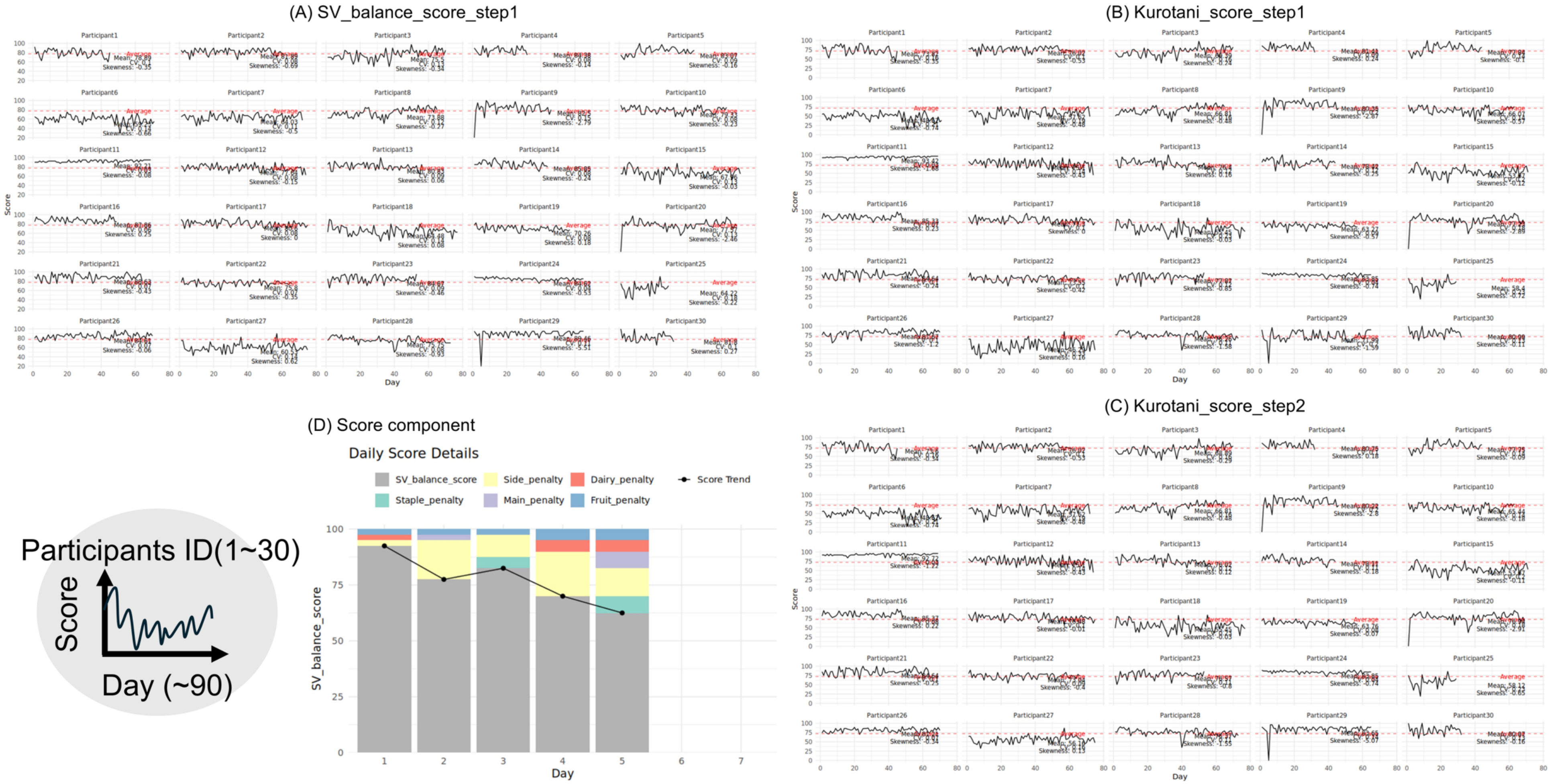

**Fig D.** Time-series of scores across participants (N = 30; 1803 person-days)

Person-level line plots are depicted for each of the three dietary scoring methods: SV balance score step1 (A), Kurotani score step1 (B), and Kurotani score step2 (C). Each subplot displays the daily score trajectory for one participant, with the horizontal axis representing days and the vertical axis indicating the score. The red dashed line represents the score across all participants for each scoring method. These plots illustrate the within- and between-participant variability in dietary balance over time. Panel (D) presents a schematic representation of the score components, illustrating how individual food group scores are aggregated to calculate the total dietary balance score on SV balance score.

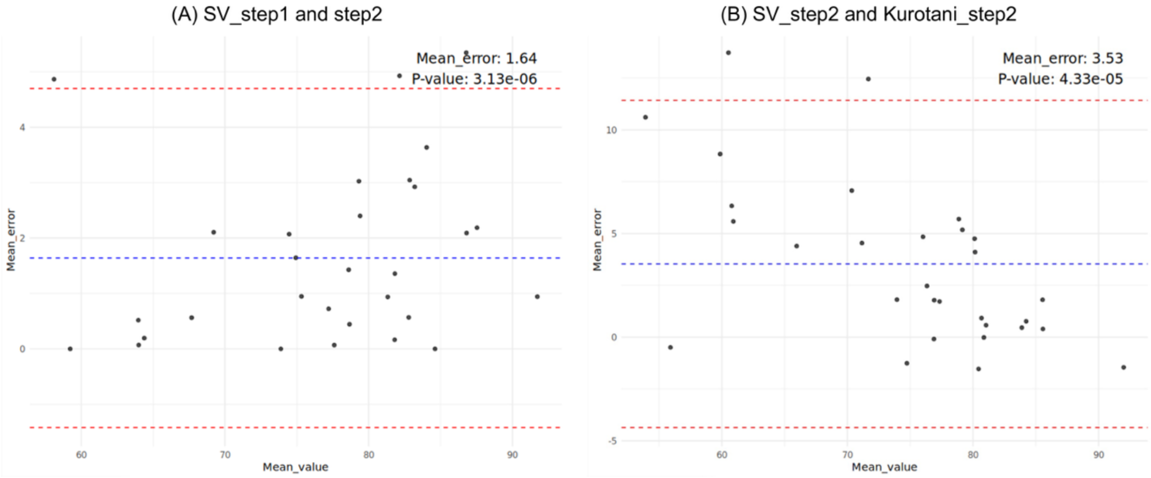

**Fig E.** Agreement between different dietary scoring methods assessed by Bland–Altman analysis

Bland–Altman plots were constructed to evaluate the agreement between (A) SV balance score step1 and SV balance score step2 and (B) SV balance score step2 and Kurotani score step2. The horizontal axis represents the mean of the two scores, and the vertical axis represents their difference (mean error). The red dashed line indicates the limits of agreement (LoA = mean difference $\pm$ 1.96 $\times$ SD), and the blue dashed line represents the mean bias. Paired tests detected statistically significant differences.

**Table C**. Variable importance in the SV category: β coefficients from the LMM

| **Variables** | | **SV balance score step1** | | **SV balance score step2** | | **Kurotani score step1** | | **Kurotani score step2** | |
|---|---|---|---|---|---|---|---|---|---|
| | | **β coefficient, 95% CI** | ***P*-value** | **β coefficient, 95% CI** | ***P*-value** | **β coefficient, 95% CI** | ***P*-value** | **β coefficient, 95% CI** | ***P*-value** |
| Food group | Staple dishes | 4.695 (4.287, 5.102) | < .001 | 4.597 (4.154, 5.040) | < .001 | 4.919 (4.265, 5.573) | < .001 | 4.514 (3.933, 5.093) | < .001 |
| | Side dishes | 5.926 (5.502, 6.349) | < .001 | 5.915 (5.455, 6.374) | < .001 | 2.522 (1.844, 3.200) | < .001 | 4.674 (4.073, 5.275) | < .001 |
| | Main dishes | 1.047 (0.661, 1.433) | < .001 | −0.191 (−0.611, 0.228) | 0.372 | 2.031 (1.412, 2.651) | < .001 | 2.087 (1.538, 2.636) | < .001 |
| | Dairy | −0.060 (−0.566, 0.446) | 0.816 | −0.216 (−0.765, 0.333) | 0.441 | 1.254 (0.444, 2.064) | 0.002 | 1.200 (0.482, 1.918) | 0.001 |

| | | | | | | | | | |
|---|---|---|---|---|---|---|---|---|---|
| | Fruits | 2.508 (2.126, 2.891) | < .001 | 2.491 (2.075, 2.907) | < .001 | 4.888 (4.274, 5.501) | < .001 | 4.720 (4.176, 5.264) | < .001 |
| Model fit | AIC | 11331.67 | | 11630.60 | | 13028.07 | | 12594.66 | |
| | BIC | 11375.65 | | 11674.58 | | 13072.05 | | 12638.63 | |
| | REML | 11315.70 | | 11614.60 | | 13012.10 | | 12578.70 | |

LMMs were constructed for each dietary score, treating the five food groups as fixed effects and Participant ID as a random effect. Standardised variables were used as inputs, and missing values were recorded as 0. $\beta$ coefficients and *P*-values are reported, and model fit was evaluated via the AIC, BIC, and REML. Additionally, Type II ANOVA (Wald chi-square test) was applied to assess the significance of fixed effects. Since the *P*-values were identical to those reported in the LMM outputs (t tests), the ANOVA results are not presented separately in the table.

**Table D**. HLM of daily lifestyle metrics and the SV balance scores from the questionnaire and wearables (1803 person-days)

| **Device** | **Variable** | **Meaning / day** | **VPC, ICC** | **exp ($\beta$), $\beta$, 95% CI** | ***P*-value** |
| --- | --- | --- | --- | --- | --- |
| Tablet | Breakfast | Whether breakfast was consumed (Yes = 1, No = 0) | 0.650 | 1.105 (1.075, 1.137) | $< .001$ |
| | Lunch | Whether lunch was consumed (Yes = 1, No = 0) | 0.685 | 1.067 (1.042, 1.092) | $< .001$ |
| | Dinner | Whether dinner was consumed (Yes = 1, No = 0) | 0.178 | 1.086 (1.055, 1.118) | $< .001$ |
| | Snacks | Whether snacks were consumed (Yes = 1, No = 0) | 0.662 | 1.010 (0.992, 1.028) | 0.264 |
| | Sugary beverages | Whether sugary beverages were consumed (Yes = 1, No = 0) | 0.771 | 1.024 (1.003, 1.044) | 0.022 |

| | | | | | |
|---|---|---|---|---|---|
| | SV zero counts | Number of food groups with SV = 0 | 0.387 | −0.021(−0.023, −0.019) | < .001 |
| | Total SV intakes | Sum of SVs across the five food groups | 0.760 | 0.149 (0.138, 0.160) | < .001 |
| Fitbit | Step counts | Steps | 0.381 | −40.500 (−58.689, −22.311) | < .001 |
| | 24h TST | Sum of the min of nocturnal main sleep episode and any app-identified naps ending on the same calendar day | 0.507 | −0.068 (−0.443, 0.306) | 0.720 |
| Oura Ring | Step counts | Steps | 0.465 | −30.000 (−47.679, −12.321) | 0.001 |
| | 24h TST | Sum of the min of nocturnal main sleep episode and any app- | 0.619 | 0.153 (−0.127, 0.432) | 0.284 |

| | | |
|---|---|---|
| | | identified naps ending on the same calendar day |

Eleven indicators from dietary logs (Tablet) and devices (Tablet, Fitbit Inspire2™, and Oura Ring) were analysed using HLMs. SV balance score step2 was modelled as a fixed effect, with Participant ID as a random effect to account for repeated daily measures. **Tablet-derived indicators**: Breakfast, lunch, dinner, snacks, and sugary beverages: whether breakfast/lunch/dinner/snacks/sugary beverages were consumed (1 = Yes, 0 = No), SV zero count total SV intake. **Fitbit/Oura Ring-derived indicators**: Step counts, 24h TST.

**Table E**. Descriptive statistics of daily lifestyle metrics

| **Variable** | Mean ± SD | CV | median | IQR | min | max |
|---|---|---|---|---|---|---|
| Breakfast (Yes = 1, No = 0) | 0.93 ± 0.26 | 0.28 | 1.0 | 0.0 | 0.0 | 1.0 |
| Lunch (Yes = 1, No = 0) | 0.98 ± 0.14 | 0.41 | 1.0 | 0.0 | 0.0 | 1.0 |
| Dinner (Yes = 1, No = 0) | 0.98 ± 0.15 | 0.14 | 1.0 | 0.0 | 0.0 | 1.0 |
| Snacks (Yes = 1, No = 0) | 0.42 ± 0.49 | 1.17 | 0.0 | 1.0 | 0.0 | 1.0 |
| Sugary beverages (Yes = 1, No = 0) | 0.26 ± 0.44 | 1.70 | 0.0 | 1.0 | 0.0 | 1.0 |
| SV zero counts | 0.17 ± 0.47 | 2.80 | 0.0 | 5.0 | 0.0 | 5.0 |
| Total SV intakes | 14.73 ± 4.38 | 0.30 | 14.5 | 5.0 | 0.0 | 28.0 |
| Step counts (Fitbit/steps) | 6143.68 ± 3909.37 | 0.64 | 5584.0 | 5635.0 | 62.0 | 27800.0 |
| 24h TST (Fitbit/min) | 402.77 ± 89.08 | 0.22 | 400.0 | 109.5 | 151.0 | 837.0 |
| Step counts (Oura Ring/steps) | 7410.62 ± 4059.63 | 0.55 | 6876.0 | 5944.0 | 132.0 | 25222.0 |
| 24h TST (Oura Ring/min) | 399.35 ± 75.25 | 0.19 | 395.0 | 89.5 | 184.5 | 688.0 |

Day-level variables from dietary logs (Tablet) and wearables (Fitbit Inspire2™ and Oura Ring). Values are presented as mean ± SD, coefficient of variation (CV = SD/mean), median, interquartile range (IQR), minimum, and maximum. Binary items are coded Yes = 1, No = 0. Units: steps/day for ‘Step counts’; minutes/day for ‘24h TST’; ‘Total SV intake’ is the sum of servings across the five food groups; ‘SV zero count’ is the number of food groups with zero SVs (0–5).

**Table F.** Multiple regression analyses between SV balance score, CV, skewness, and participant characteristics from the questionnaire at visit 1 (N = 30)

| Variable (Unit) | SV balance score | | SV balance score CV | | SV balance score Skewness | |
| --- | --- | --- | --- | --- | --- | --- |
| | β coefficient, 95% CI | *P*-value | β coefficient, 95% CI | *P*-value | β coefficient, 95% CI | *P*-value |
| **Years of education (years) [mean ± SD]** | 0.969 (−0.175, 2.113) | 0.109 | −0.006 (−0.011, −0.002) | **0.014** | 0.073 (−0.082, 0.228) | 0.366 |
| **Annual income last year (10,000 yen) [mean ± SD]** | 0.031 (0.011, 0.051) | **0.006** | 0.000(0.000, 0.00) | 0.071 | −0.002 (−0.004, 0.001) | 0.332 |
| Stroke (%, Yes = 1, No = 0) | −11.114 (−27.144, 4.916) | 0.186 | 0.045 (−0.025, 0.116) | 0.220 | 0.325 (−1.845, 2.496) | 0.771 |
| Hypertension (%, Yes = 1, No = 0) | −0.942 (−6.978, 5.093) | 0.762 | −0.002 (−0.029, 0.024) | 0.867 | 0.092 (−0.699, 0.882) | 0.822 |

| | | | | | | |
|---|---|---|---|---|---|---|
| Heart disease (%, Yes = 1, No=0) | −3.309 (−11.905, 5.287) | 0.458 | 0.019 (−0.019, 0.056) | 0.337 | −0.775 (−1.871, 0.322) | 0.178 |
| Diabetes (%, Yes = 1, No=0) | 0.911 (−6.834, 8.657) | 0.819 | −0.009 (−0.043, 0.025) | 0.603 | 0.020 (−0.995, 1.034) | 0.97 |
| **Dyslipidaemia (%, Yes = 1, No=0)** | −6.784 (−13.056, −0.511) | **0.044** | 0.015 (−0.014, 0.044) | 0.314 | 0.250 (−0.636, 1.136) | 0.586 |
| Gout (%, Yes = 1, No = 0) | 3.941 (−4.511, 12.393) | 0.369 | 0.002 (−0.035, 0.04) | 0.902 | −0.381 (−1.496, 0.733) | 0.509 |
| **Fatty liver (%, Yes = 1, No = 0)** | 2.458 (−13.848, 18.765) | 0.770 | 0.041 (−0.029, 0.110) | 0.262 | −2.201 (−4.157, −0.245) | **0.037** |
| **Anaemia (%, Yes = 1, No = 0)** | 0.775 (−7.626, 9.177) | 0.858 | 0.018 (−0.018, 0.054) | 0.334 | −1.443 (−2.387, −0.499) | **0.006** |

To examine the associations between dietary score features and participants’ characteristics, MLR analyses were performed (N = 30). The SV balance score mean, CV, and skewness were each used as dependent variables. Each characteristic was entered as an independent variable, with age, sex, and BMI included as covariates. For each model, the regression coefficient ($\beta$), 95% CI, and *P*-value are reported. Descriptive statistics (mean ± SD) are presented as well.
